# Genetics-Informed Assessment of Reverse Remodeling and Myocardial Recovery in Advanced Dilated Cardiomyopathy: Current Practice and the RECAST-DCM Proposal

**DOI:** 10.64898/2026.12.10.26370142

**Authors:** Carles Díez-López, Quan M. Bui, Stavros G. Drakos, Alison Brann, Eleni Tseliou, Omar Wever-Pinzon, Giulio Cacioli, Guglielmo Gallone, Barbara A. Pisani, Nadia Fida, Van-Khue Ton, Federica Valente, Guy A. MacGowan, Esther E. Vorovich, Antonio Loforte, Yasushi Sakata, Evgenij V. Potapov, Jennifer A. Cowger, Emma J. Birks, Phyllis Billia, Ajith P. Nair, Anthony J. Kanelidis, Aiste Monika Jakstaite, David Couto-Mallón, María J. Ruiz-Cano, Evan P. Kransdorf, Hanna J. Tadros, Daniel Zimpfer, Lorena Herrador, José González-Costello, Snehal Patel, Ray E. Hershberger, the VAD Wean Recovery Network Genetics and Cardiomyopathies Working Group and the DCM Consortium

**Affiliations:** Advanced Heart Failure and Heart Transplant Unit, Cardiology Department, Hospital Universitari de Bellvitge, IDIBELL, Universitat de Barcelona, L’Hospitalet de Llobregat, Barcelona, Spain; Advanced Heart Failure and Heart Transplant Program, University of California San Diego, La Jolla, California, USA; Utah Cardiac Recovery Program and Division of Cardiovascular Medicine, University of Utah Health and School of Medicine, Salt Lake City, Utah, USA; Advanced Heart Failure & Transplant Cardiology, Miami Transplant Institute, Florida, USA; Cardiac Surgery and Heart Transplant Unit, Azienda Ospedaliera San Camillo Forlanini, Rome, Italy; Cardiovascular and Thoracic Department, Città della Salute e della Scienza Hospital, University of Turin, Turin, Italy; Atrium Health Wake Forest Baptist and Wake Forest University School of Medicine, Winston-Salem, North Carolina, USA; Houston Methodist, Houston, Texas, USA; Massachusetts General Hospital and Mass General Brigham, Harvard Medical School, Boston, Massachusetts, USA; Hôpital Erasme, Université libre de Bruxelles, Brussels, Belgium; Newcastle upon Tyne Hospitals NHS Foundation Trust and Newcastle University, Newcastle upon Tyne, United Kingdom; Northwestern University Feinberg School of Medicine and Northwestern Medicine, Chicago, Illinois, USA; Mechanical Circulatory Support and Cardiac Surgery Program, University of Turin/Città della Salute e della Scienza, Turin, Italy; Department of Cardiovascular Medicine, Osaka University Graduate School of Medicine, Suita, Japan; Deutsches Herzzentrum der Charité, Charité – Universitätsmedizin Berlin, Berlin, Germany; Henry Ford Heart & Vascular Institute, Henry Ford Health, Detroit, Michigan, USA; Division of Cardiovascular Medicine, University of Kentucky, Lexington, Kentucky, USA; Peter Munk Cardiac Centre, Toronto General Hospital-University Health Network, University of Toronto, Toronto, Ontario, Canada; Texas Heart Institute, Houston, Texas, USA; Section of Cardiology, Department of Medicine, University of Chicago Medicine, Chicago, Illinois, USA; Department of Cardiology and Angiology, Hannover Medical School, Hannover, Germany; Advanced Heart Failure and Heart Transplant Unit, Cardiology Department, Complexo Hospitalario Universitario de A Coruña (CHUAC), A Coruña, Spain; Clinic for Thoracic and Cardiovascular Surgery, Heart and Diabetes Center North Rhine-Westphalia, Ruhr-University Bochum, Bad Oeynhausen, Germany; Smidt Heart Institute, Cedars-Sinai Medical Center, Los Angeles, California, USA; Department of Pediatrics, Baylor College of Medicine, Houston, Texas, USA; Center for Heart Failure, Transplantation and Mechanical Circulatory Support at the Northwell Transplant Institute, New York, USA; Centro de Investigación Biomédica en Red de Enfermedades Cardiovasculares (CIBER-CV), Instituto de Salud Carlos III, Madrid, Spain; Department of Internal Medicine, Division of Cardiology, the Davis Heart and Lung Research Institute, and the DCM Consortium, The Ohio State University, Columbus, Ohio, USA; Division of Cardiology, Texas Children’s Hospital, Houston, Texas, USA; Department of Cardiac Surgery, Medical University of Vienna, Vienna, Austria

**Keywords:** LVAD, myocardial recovery, dilated cardiomyopathy, genetics

## Abstract

Dilated cardiomyopathy (DCM), a major pathway to Stage D heart failure, spans genetic, inflammatory, toxic, arrhythmic, peripartum, and other subtypes, with different capacities for left ventricular reverse remodeling. Mechanical unloading with a left ventricular assist device (LVAD) produces reverse remodeling in many patients, yet recovery sufficient for weaning in few. Whether genetics, clinical classification, or phenotype modifiers determine recovery during LVAD support has not been studied systematically, and the likelihood of reverse remodeling, which should inform the choice among heart transplantation, mechanical circulatory support, and continued medical therapy, cannot currently be predicted. In a survey of 22 centers of the VAD Wean Recovery Network (2024–2026), genetic testing, family evaluation, advanced imaging, and tissue characterization varied widely, and genetic information was perceived to influence LVAD implantation and weaning decisions in only 18% and 27% of centers, respectively.

We describe the rationale and design of RECAST-DCM (REcovery Characterization via genetics And Substrate-phenoTyping in DCM), a prospective multicenter study of the VAD Wean Recovery Network and the DCM Consortium. Patients with DCM will be enrolled at evaluation for advanced heart failure therapies and followed in all treatment pathways. Genome sequencing and family data will be integrated with phenotype modifiers, imaging, hemodynamics, myocardial tissue, circulating biomarkers, and serially banked biospecimens, and analyzed against standardized outcomes of reverse remodeling, myocardial recovery, and survival. The primary endpoint will be the highest state reached by 12 months of LVAD support. We hypothesize that this integration will predict reverse remodeling and myocardial recovery better than current clinical predictors.

**Key messages:**

- Genetic and family data, advanced imaging, and myocardial tissue characterization are not yet perceived to influence advanced HF treatment decisions, which rely mainly on conventional clinical data.
- Myocardial recovery potential, a biological construct that combines genetics and family data with phenotype modifiers, imaging, hemodynamics, and myocardial tissue, is not captured by HF severity or clinical classification alone and should inform the choice among all advanced HF therapies, not only LVAD weaning.
- RECAST-DCM, a VAD Wean Recovery Network and DCM Consortium study, will enroll patients with DCM at evaluation for advanced HF therapies before the therapeutic decision and test whether these integrated data predict reverse remodeling and myocardial recovery.

**Graphical Abstract:** 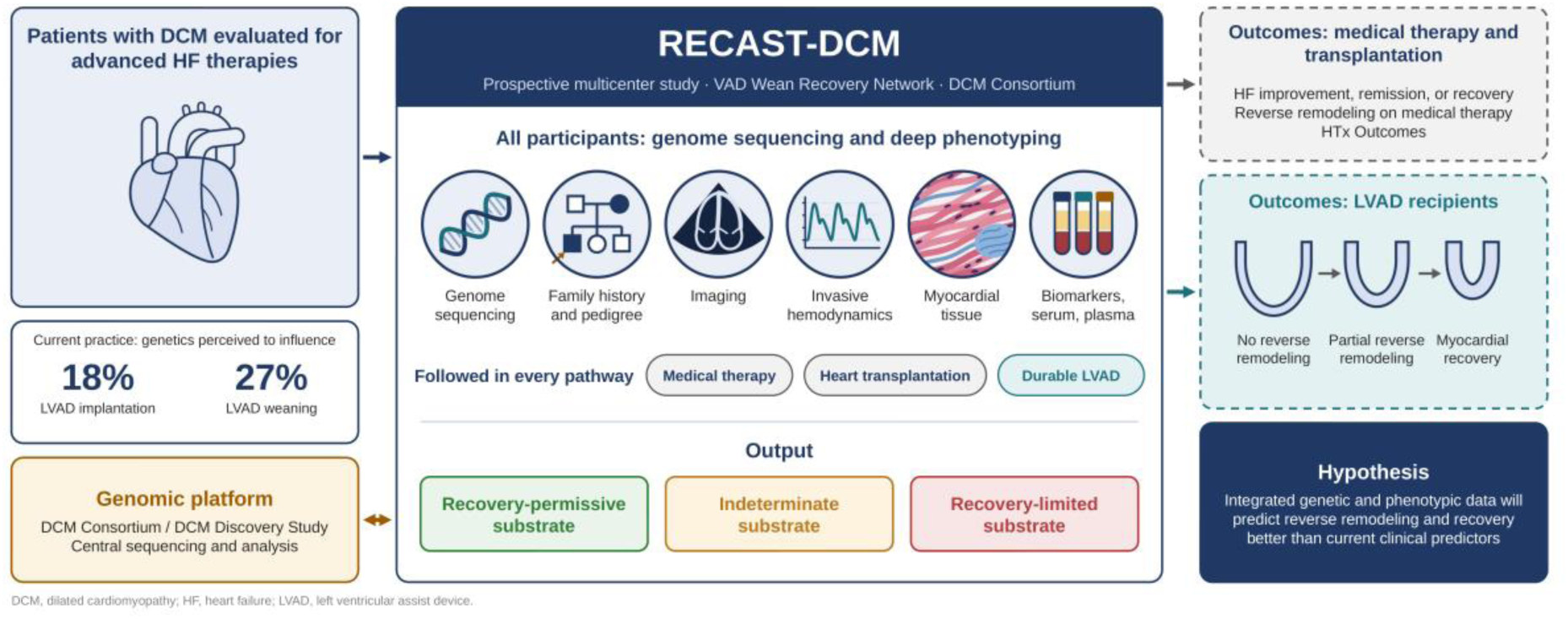

## 1. Introduction

Cardiomyopathies are recognized causes of advanced heart failure (HF) that may require durable left ventricular assist device (LVAD) support, temporary mechanical circulatory support (MCS), or heart transplantation (HTx) (1–3). Advances in cardiovascular genetics, multimodality imaging, and disease-specific therapies have replaced generic cardiomyopathy classifications with precision diagnoses that inform treatment pathways, prognosis, and the care of patients and their families (3–6).

Dilated cardiomyopathy (DCM), a major pathway to Stage D HF (1,2), comprises biologically diverse substrates. Mechanical unloading combined with optimized guideline-directed medical therapy (GDMT) produces left ventricular reverse remodeling (LVRR) in a substantial proportion of patients, whereas myocardial recovery sufficient to allow LVAD explantation or decommissioning is achieved in few (7–11). Explantation therefore captures only a small proportion of patients with LVRR. LVRR short of explantation defines candidacy for weaning assessment and may inform device-speed settings, GDMT titration, and the timing of transplant listing. Long-term data from the VAD Wean Recovery Network show that patients weaned after meeting institution-specific recovery criteria have survival free of HTx or LVAD reimplantation comparable to that of transplant recipients, with fewer rehospitalizations (12). Pathogenic genetic variants are associated with less frequent LVRR in medically treated patients, in a gene-dependent manner (13), but whether genetics, clinical classification, or phenotype modifiers determine LVRR and recovery after LVAD support has not been studied systematically.

The likelihood of LVRR bears on the choice and timing of HTx and durable or temporary MCS, including bridge-to-decision strategies (1,2), yet these decisions rarely rest on a systematic assessment of the myocardial substrate. Herein we describe current practice patterns and knowledge gaps based on survey data. We then outline the rationale and design of RECAST-DCM (REcovery Characterization via genetics And Substrate-phenoTyping in DCM), a prospective multicenter study proposed by the VAD Wean Recovery Network in collaboration with the DCM Consortium to derive and test predictors of LVRR and myocardial recovery and to assess how they could inform advanced HF therapeutic decisions (Figure 1).

**Figure 1.**
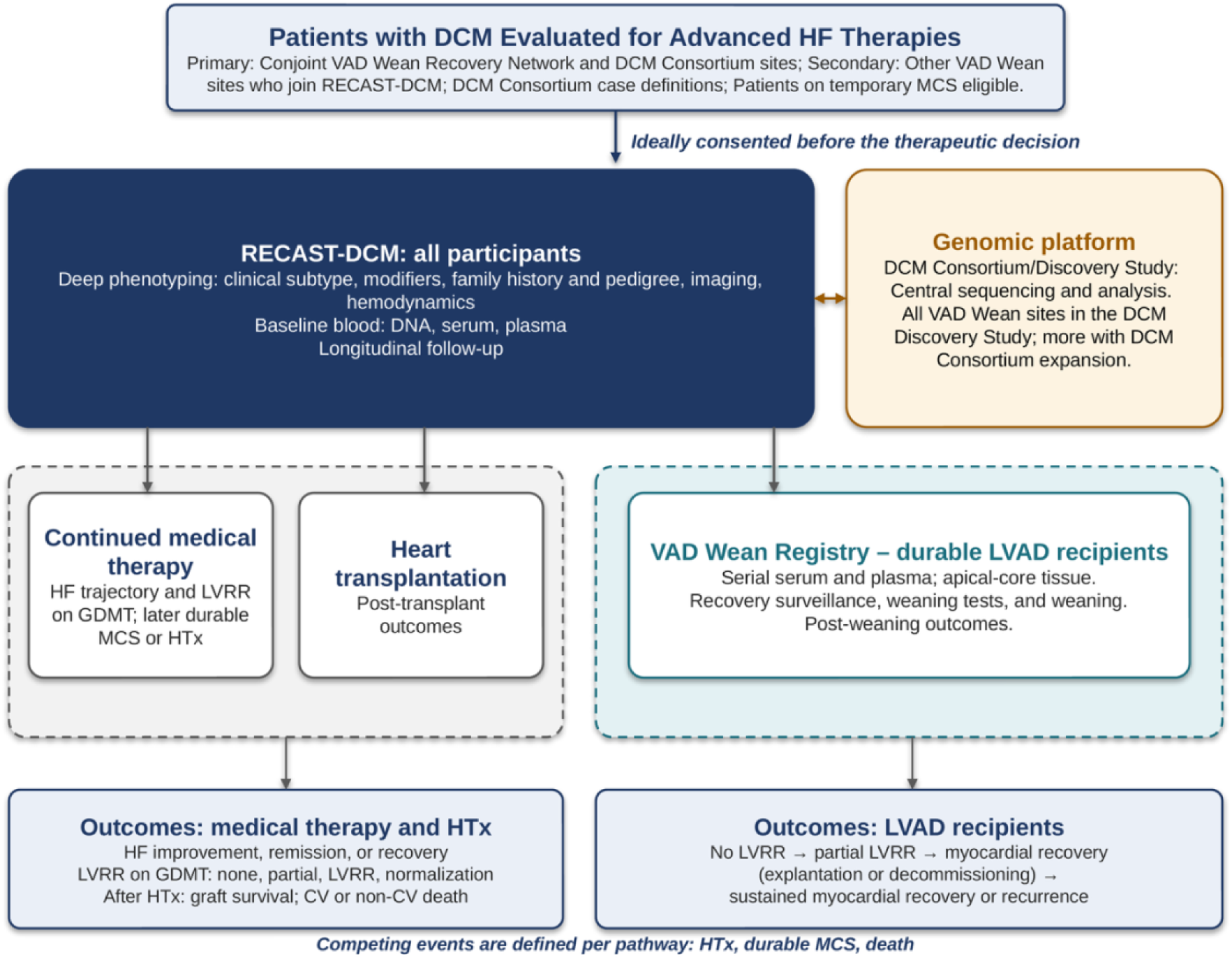
Proposed architecture of RECAST-DCM. Patients with DCM are enrolled at evaluation for advanced HF therapies, ideally before the therapeutic decision and in all cases before durable LVAD implantation or HTx, and undergo deep phenotyping, baseline blood sampling, and genome sequencing. Participants are followed whichever therapy they receive; patients who do not receive an LVAD form the comparator cohort, and LVAD recipients are co-enrolled in the VAD Wean Registry. Outcomes and competing events are defined per pathway (Section 4.4). The DCM Consortium provides the genomic platform and EHR access at conjoint DCM Discovery Study and RECAST-DCM sites. CV, cardiovascular; DCM, dilated cardiomyopathy; EHR, electronic health record; GDMT, guideline-directed medical therapy; HF, heart failure; HTx, heart transplantation; LVAD, left ventricular assist device; LVRR, left ventricular reverse remodeling; MCS, mechanical circulatory support.

## 2. Current practice: a multicenter Working Group survey

### 2.1 Survey design and interpretive boundaries

The survey aimed to characterize current practice in cardiovascular genetics–informed evaluation, cardiomyopathy phenotyping, and myocardial recovery assessment. The VAD Wean Recovery Network is an international, multicenter collaboration established in 2022 and coordinated by the University of Utah (12), comprising 60 participating centers. Thirty-six Working Group centers were invited to complete a cross-sectional electronic survey (Microsoft Forms, or an abridged Excel version for one center; responses received November 2024–August 2025), with one designated advanced HF/MCS specialist responding per program (instrument in Supplementary Appendix 1). In October 2026, centers were invited to review their previous responses and those that had not responded to complete the survey; 1 center updated its response and 3 responded for the first time. Valid responses were confirmed by the corresponding and co-corresponding authors. Items are reported as counts over the centers answering each item (denominators therefore vary), center-level estimates as median (range), and rankings as mean rank; “maybe” was retained as a separate category, and free-text barriers were grouped into descriptive, non-mutually exclusive themes. No inferential testing was performed and no patient-level data were collected.

### 2.2 Respondent-center profile, survey origin, and cardiomyopathy spectrum

The 22 responding centers reported a total of 6,799 LVAD recipients (20 centers reporting); 20 centers (91%) had weaned at least one patient, for a total of 243 weaned patients (Table 1; Supplementary Figure 1).

**Table 1.**
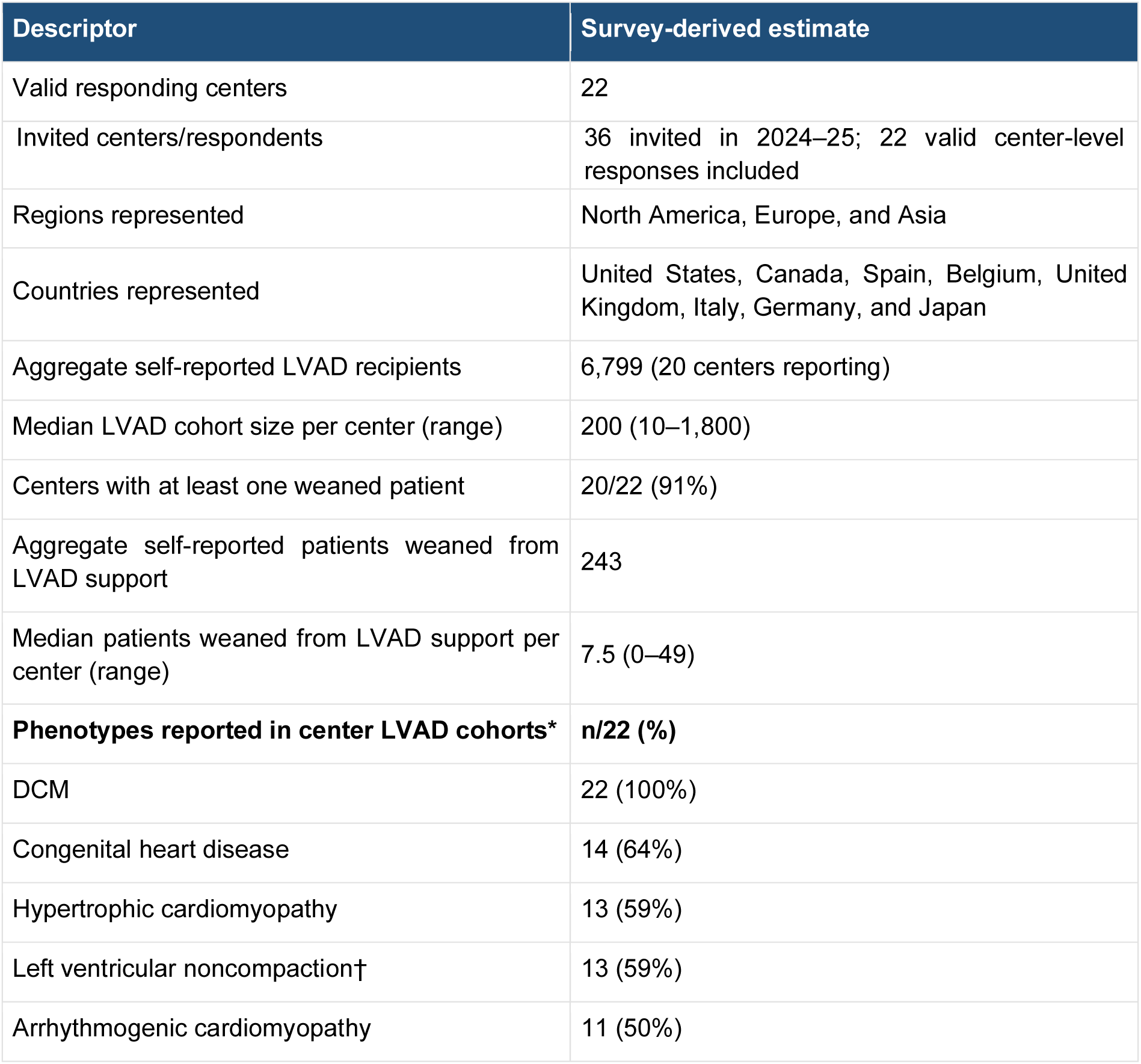
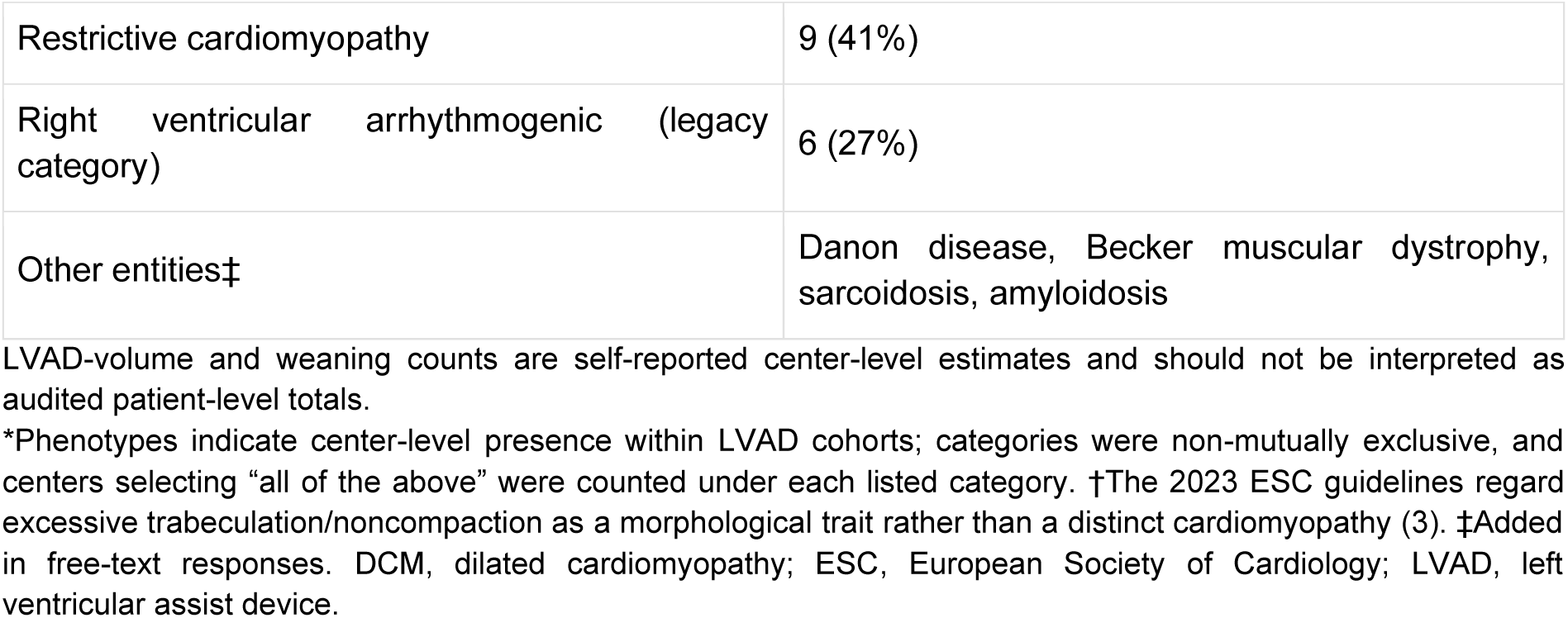
Respondent-center profile and survey-network origin.

| **Descriptor** | **Survey-derived estimate** |
|---|---|
| Valid responding centers | 22 |
| Invited centers/respondents | 36 invited in 2024–25; 22 valid center-level responses included |
| Regions represented | North America, Europe, and Asia |
| Countries represented | United States, Canada, Spain, Belgium, United Kingdom, Italy, Germany, and Japan |
| Aggregate self-reported LVAD recipients | 6,799 (20 centers reporting) |
| Median LVAD cohort size per center (range) | 200 (10–1,800) |
| Centers with at least one weaned patient | 20/22 (91%) |
| Aggregate self-reported patients weaned from LVAD support | 243 |
| Median patients weaned from LVAD support per center (range) | 7.5 (0–49) |
| **Phenotypes reported in center LVAD cohorts\*** | **n/22 (%)** |
| DCM | 22 (100%) |
| Congenital heart disease | 14 (64%) |
| Hypertrophic cardiomyopathy | 13 (59%) |
| Left ventricular noncompaction† | 13 (59%) |
| Arrhythmogenic cardiomyopathy | 11 (50%) |
| Restrictive cardiomyopathy | 9 (41%) |
| Right ventricular arrhythmogenic (legacy category) | 6 (27%) |
| Other entities‡ | Danon disease, Becker muscular dystrophy, sarcoidosis, amyloidosis |

LVAD-volume and weaning counts are self-reported center-level estimates and should not be interpreted as audited patient-level totals.
\*Phenotypes indicate center-level presence within LVAD cohorts; categories were non-mutually exclusive, and centers selecting “all of the above” were counted under each listed category. †The 2023 ESC guidelines regard excessive trabeculation/noncompaction as a morphological trait rather than a distinct cardiomyopathy (3). ‡Added in free-text responses. DCM, dilated cardiomyopathy; ESC, European Society of Cardiology; LVAD, left ventricular assist device.

### 2.3 Genetic testing and its perceived influence on LVAD decisions

Routine genetic testing was reported by 12/22 centers (55%), predominantly multigene panels, yet genetic results were perceived to influence LVAD implantation decisions in only 4/22 (18%; 7/22 [32%] maybe) and weaning assessment in 6/22 (27%; 6/22 [27%] maybe), consistent with prior reports of variable genetic testing practices in patients undergoing HTx or LVAD implantation (14). No center routinely tested patients with DCM and significant coronary artery disease (CAD; 14/22 [64%] maybe), suggesting that mixed or ischemic-appearing substrates remain incompletely characterized.

### 2.4 Family evaluation and barriers

Family history was routinely documented by 19/22 centers (86%), but downstream evaluation was less consistent: pedigree construction 9/22 (41%), first-degree phenotype screening 5/22 (23%), and genetic counseling 6/22 (27%); ancestry, race, or ethnicity was not routinely captured by 7/22 (32%). The most frequent barriers were perceived low pre-test probability (6/22, 27%) and cost or reimbursement (5/22, 23%) for genetic testing, and relative or patient refusal and logistics (8/22 each, 36%) for family evaluation; reimbursement and embedded genetics workflows are therefore modifiable targets (15).

### 2.5 Phenotype, imaging, arrhythmia, and pathology evaluations

Phenotype was the main reported determinant: clinical classification guided LVAD implantation and weaning decisions in 14/22 centers (64%) each, and phenotype modifiers were perceived to influence implantation in 18/21 (86%) and weaning in 16/21 (76%); peripartum, inflammatory, and alcohol- or toxic-related cardiomyopathies ranked highest and ischemic disease lowest for perceived recovery potential. Routine pre-implant cardiovascular magnetic resonance (CMR; 11/21, 52%) and positron emission tomography (1/21, 5%) were uncommon. Routine pathology of the LV apical core was reported by 14/21 (67%) and ventricular arrhythmias during support were commonly considered unfavorable for weaning (ventricular tachycardia 14/21 [67%]; ventricular fibrillation 11/21 [52%]). These gaps are summarized in Table 2.

**Table 2.**
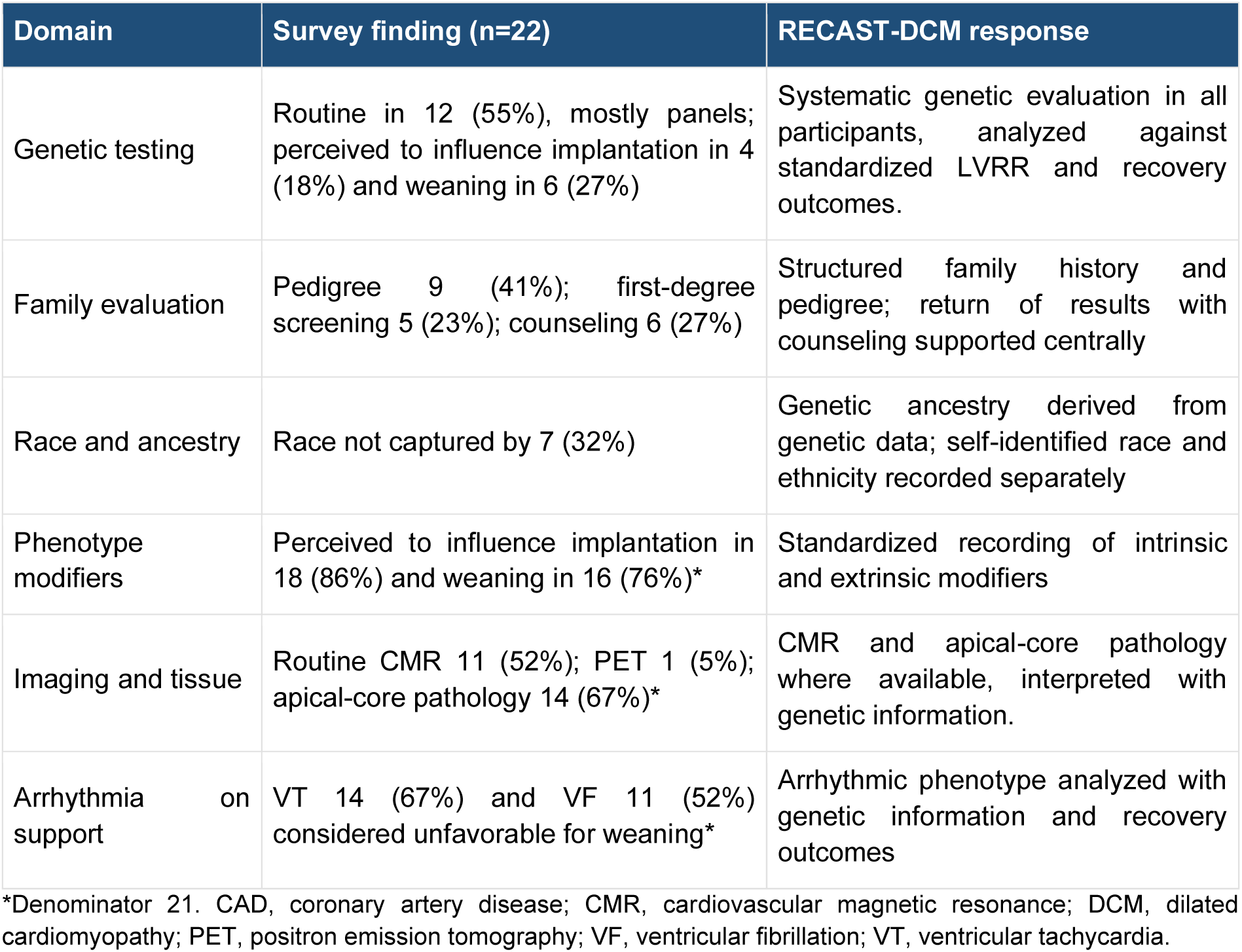
Survey-derived practice gaps and the corresponding RECAST-DCM response.

| **Domain** | **Survey finding (n=22)** | **RECAST-DCM response** |
|---|---|---|
| Genetic testing | Routine in 12 (55%), mostly panels; perceived to influence implantation in 4 (18%) and weaning in 6 (27%) | Systematic genetic evaluation in all participants, analyzed against standardized LVRR and recovery outcomes. |
| Family evaluation | Pedigree 9 (41%); first-degree screening 5 (23%); counseling 6 (27%) | Structured family history and pedigree; return of results with counseling supported centrally |
| Race and ancestry | Race not captured by 7 (32%) | Genetic ancestry derived from genetic data; self-identified race and ethnicity recorded separately |
| Phenotype modifiers | Perceived to influence implantation in 18 (86%) and weaning in 16 (76%)* | Standardized recording of intrinsic and extrinsic modifiers |
| Imaging and tissue | Routine CMR 11 (52%); PET 1 (5%); apical-core pathology 14 (67%)* | CMR and apical-core pathology where available, interpreted with genetic information. |
| Arrhythmia on support | VT 14 (67%) and VF 11 (52%) considered unfavorable for weaning* | Arrhythmic phenotype analyzed with genetic information and recovery outcomes |

\*Denominator 21. CAD, coronary artery disease; CMR, cardiovascular magnetic resonance; DCM, dilated cardiomyopathy; PET, positron emission tomography; VF, ventricular fibrillation; VT, ventricular tachycardia.

### 2.6 Limitations of the survey

The survey evidence is center-level, self-reported, and descriptive. Respondents were from a group already enriched for LVAD-recovery expertise, and non-response may introduce selection bias. Center-level LVAD and weaning counts were not externally audited, free-text barriers were grouped without formal qualitative coding, and the instrument was not formally pilot-tested or validated. Denominators are small, so proportions are imprecise.

## 3. Biological rationale for cardiovascular genetics–informed phenotyping

### 3.1 Beyond global clinical classification

We consider LVRR and myocardial recovery to be biological processes that reflect interactions between genetics, phenotype modifiers, and the response to unloading and GDMT. Clinical classification labels such as ischemic, nonischemic, or idiopathic cardiomyopathy remain useful but are biologically incomplete. Idiopathic DCM has a substantial genetic basis (6,16) and may reflect monogenic or oligogenic disease (17), or genetic susceptibility expressed through peripartum cardiomyopathy (PPCM) (16,18,19), alcohol-related (19,20), tachycardia-associated (21), arrhythmic (22), immune- or myocarditis-mediated (23–26), or other intrinsic or extrinsic modifier mechanisms. Similarly, CAD may coexist with a nonischemic, potentially inherited cardiomyopathy, termed dual cardiomyopathy (27).

### 3.2 Genetic architecture and recovery potential

Genetic information also informs family screening and cascade testing and helps to interpret apparently sporadic, late-onset, or mixed phenotypes. Pathogenic or likely pathogenic variants are enriched among patients with DCM who reach LVAD support or HTx (5) and are common in explanted hearts (14,28), and in nonischemic DCM they are associated with less frequent LVRR and more arrhythmic and HF events (13). Their effect on remodeling, however, depends on the gene. Carriers of *TTN* truncating variants have shown substantial improvement in LV ejection fraction (LVEF) with medical therapy (29), and recovery has been reported in carriers supported with an LVAD (30), whereas *LMNA*, *FLNC*, and *DSP* variants have been associated with HF progression and arrhythmic risk with minimal remodeling (3,13,29). The effect of a given variant may also depend on clinical context: in PPCM, *TTN* truncating variants were associated with a lower LVEF at 1 year (18).

### 3.3 Intrinsic, extrinsic, and reversible phenotype modifiers

Modifiers such as hypertension, ischemia amenable to revascularization, alcohol, and other toxic or metabolic stressors, whether intrinsic or extrinsic and whether reversible or not, are not encompassed within diagnostic categories. They nonetheless influence recovery potential and must be recorded explicitly to interpret recovery outcomes. We distinguish them from the clinical classification and etiologic subtype of the cardiomyopathy, and from exposure and response to therapy, which will be recorded separately. These modifiers may act on a genetic background: polygenic background modulates disease expression in carriers of rare DCM variants (31,32), and tachycardia-associated, peripartum, alcohol-related, and cancer therapy–related cardiomyopathies have both monogenic and polygenic contributions (18–21,33). Cardiomyopathies termed “acquired” may therefore arise on a background of genetic susceptibility, as DCM does, and recovery potential within a single clinical label may be heterogeneous. In alcohol-related cardiomyopathy, for example, long-term outcomes span recovery of LV function (37% of patients), stabilization without improvement (33%), and progression to cardiovascular death or HTx, with similar recovery after abstinence or reduction to moderate intake (34). Sex will be analyzed as a biological variable.

### 3.4 Imaging, hemodynamics, tissue, and molecular profiling

Imaging, invasive hemodynamics, and myocardial tissue examination provide complementary approaches to define the myocardial substrate. Echocardiography characterizes ventricular structure and function, right-heart performance, and valvular disease, while CMR adds assessment of replacement and interstitial fibrosis (late gadolinium enhancement [LGE] and extracellular volume [ECV]), edema, and inflammation where feasible (3,35). Invasive hemodynamics provide physiological assessment of ventricular performance, pulmonary vascular burden, and response to unloading (36,37).

LV apical-core tissue obtained at LVAD implantation allows myocardial biology to be examined at the onset of chronic mechanical unloading. Histopathology, immunohistochemistry, and molecular analyses may reveal the extent and pattern of fibrosis, inflammation, infiltrative disease, myocardial injury, and other features not fully captured by clinical or imaging assessment alone, including potentially treatable causes of HF (3,35).

Finally, combined epigenomic and transcriptomic profiling of apical-core tissue has shown metabolic gene reprogramming in end-stage HF (38), and in paired tissue obtained at LVAD implantation and at transplantation, patients who responded to unloading showed metabolic and redox adaptations that non-responders lacked (39). Unlike germline genetics, these molecular layers are dynamic; paired pre- and post-implant blood samples allow repeated, albeit indirect, assessment of whether they evolve differently during unloading in patients who recover and in those who do not.

### 3.5 Race, ancestry, and variant interpretation

Race is a sociopolitical and cultural construct relevant to the assessment of health outcomes, whereas ancestry reflects genetic background (40). Variant frequency, genetic architecture, and evidence supporting pathogenicity differ across populations (3,15,41–43). Ancestry informs variant interpretation, reference population selection, and evaluation of whether genetics–recovery associations are generalizable across diverse populations.

Use of race as a proxy for genetic ancestry, or incomplete characterization of ancestry, may increase rates of variants of uncertain significance and variant misclassification (44), limiting equitable access to genetic interpretation and family evaluation. Self-identified race and ethnicity may be collected as contextual variables relevant to family-screening equity and healthcare access; however, genetic ancestry should be defined using genomic data rather than demographic categories and should not be inferred from race or ethnicity.

## 4. RECAST-DCM: rationale and design

### 4.1 Hypothesis, objectives, and clinical implications

The hypothesis is that systematic integration of deep phenotyping and genetic information will predict LVRR and myocardial recovery during LVAD support better than current clinical practice, which relies on common clinical determinants and HF severity; a secondary question is the incremental contribution of genetic information when added to deep phenotyping. The primary objective is to derive and test, within RECAST-DCM, a model that predicts LVRR and myocardial recovery from standardized multidomain data; the analysis plan is beyond the scope of this document. Secondary objectives are to characterize the whole cohort evaluated for advanced HF therapies, including the clinical course of patients who receive medical therapy or HTx and LVRR on GDMT, and to improve understanding of recovery biology in advanced HF.

Tools to estimate recovery potential remain limited: the INTERMACS cardiac recovery score (I-CARS), derived from the Interagency Registry for Mechanically Assisted Circulatory Support, uses clinical variables available at LVAD implantation, such as age, duration of HF, and renal function (10), but not cardiovascular genetics, family data, or myocardial tissue. We expect the data to distinguish a recovery-permissive substrate, in which features favoring reversibility predominate, from a recovery-limited substrate, in which advanced or irreversible disease predominates, and an intermediate, indeterminate group (Figure 2).

**Figure 2.**
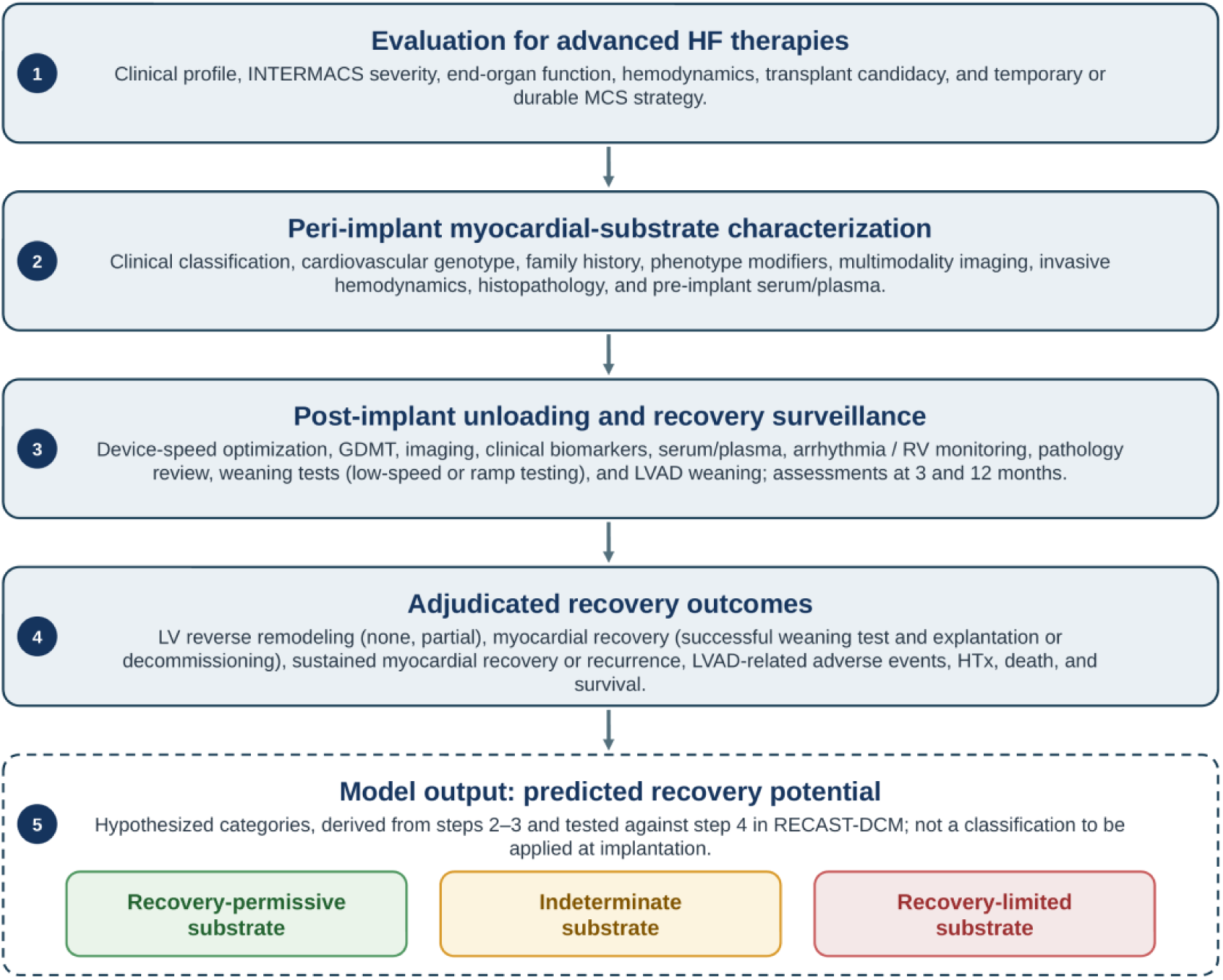
Conceptual framework for cardiovascular genetics–informed assessment of recovery potential, at evaluation for advanced HF therapies and during LVAD support. The framework distinguishes advanced HF severity from myocardial-substrate reversibility and links standardized characterization of patients enrolled at evaluation for advanced HF therapies to structured recovery surveillance, weaning assessment, and adjudicated recovery outcomes; the recovery-potential categories are the output of the predictive model, to be tested in RECAST-DCM. GDMT, guideline-directed medical therapy; HF, heart failure; HTx, heart transplantation; INTERMACS, Interagency Registry for Mechanically Assisted Circulatory Support; LV, left ventricular; LVAD, left ventricular assist device; MCS, mechanical circulatory support; RV, right ventricular.

An indeterminate substrate reflects conflicting or evolving biological information and is an expected category rather than a diagnostic failure. Recovery potential may become clearer during support: changes in ventricular structure and function, tolerance of GDMT, hemodynamic reassessment, arrhythmic burden, and weaning tests update the predicted likelihood of recovery without redefining the initial biological substrate. Beyond LVAD weaning, an estimate of recovery potential available at evaluation could inform the choice and timing of advanced HF therapy. Features of advanced or adverse biology, such as extensive fibrosis, infiltrative disease, or high-risk genotypes, may support earlier transplant listing (3,13), whereas a recovery-permissive substrate may favor temporary MCS as a bridge to decision, durable LVAD support with a planned recovery pathway, or continued GDMT optimization before HTx is considered. Because complete recovery is infrequent, such a model may be most useful clinically for identifying a recovery-limited substrate.

### 4.2 RECAST-DCM Study design and population

RECAST-DCM is proposed as a prospective, multicenter, international study conducted in parallel with the VAD Wean Registry and in collaboration with the DCM Consortium’s DCM Discovery Study (Figure 1); RECAST-DCM is at the protocol-development stage. Patients with DCM, as defined by the DCM Consortium, will be enrolled at the time of formal evaluation for advanced HF therapies (HTx or durable MCS), as defined in current guidelines (1,2), ideally before the therapeutic decision and in all cases before durable LVAD implantation or HTx, including first presentations with cardiogenic shock supported with temporary MCS as a bridge to decision, so that baseline clinical data and biological materials are complete. Detailed eligibility criteria, including the age range, will be prespecified in the protocol. DCM was chosen because it is the main substrate in which LVAD-associated recovery occurs and its genetic architecture is among the best characterized of the cardiomyopathies (4,5,10).

Participants will be followed whichever therapy they receive (durable LVAD, HTx, temporary MCS, or continued medical therapy); in contrast, the VAD Wean Registry enrolls only patients who receive an LVAD. The primary analysis of LVRR and recovery will be conducted in LVAD recipients, who can be co-enrolled in the VAD Wean Registry under its own protocol. Patients who do not receive an LVAD form the comparator cohort and are followed for the outcomes of their own pathway. RECAST-DCM is not a randomized study: because selection for LVAD support is not random, genotype–recovery associations estimated only in implanted patients are open to selection bias, and enrolling the whole evaluated cohort allows selection into LVAD therapy to be characterized and adjusted for in the analysis. Clinical data and biomarkers, including natriuretic peptide trajectories, will be obtained from the electronic health record for all participants. LV apical-core tissue will be collected at LVAD implantation where available, and serum and plasma will be stored before implantation and at 3 and 12 months of LVAD support for ancillary studies, including omics and other molecular analyses, without a prespecified assay plan within RECAST-DCM.

All participants will undergo genome sequencing, analyzed centrally with a single pipeline. At sites participating in both RECAST-DCM and the DCM Consortium, consent and sequencing will be coordinated with the DCM Discovery Study (45). Other Network centers, including those outside the United States, can provide genetic information with samples sequenced centrally where feasible and permitted by data-protection regulations. If central sequencing is not feasible, results of clinical genetic studies may be provided. Genome sequence will support analyses of rare and intermediate-effect variants, and common-variant analyses will provide polygenic risk and genetic ancestry. If clinical genetic testing has not been completed before enrollment, DCM clinical genetic testing results will be returned to probands and family members, with genetic counseling supported through the DCM Consortium model (15).

### 4.3 Core data domains

RECAST-DCM will capture information across several complementary domains:

- Clinical classification and phenotype
- Family history and family-based cardiovascular evaluation
- Genome sequencing and existing clinical genetic testing
- Intrinsic and extrinsic phenotype modifiers, including potentially reversible ones
- Echocardiographic and CMR findings, including LGE and ECV where available
- Invasive hemodynamics where available
- Medical therapy exposure and response
- Clinical biomarkers and banked serum and plasma for ancillary studies
- Clinical outcomes for patients treated with medical therapy or HTx
- LV apical-core histopathology and ancillary tissue analyses for LVAD recipients, following a harmonized minimal dataset compatible with ongoing Network histopathology studies; dedicated histopathologic and molecular analyses will be conducted as ancillary studies led by the investigators proposing them
- Recovery surveillance, weaning tests, and weaning decisions

### 4.4 Outcomes and endpoint framework

A major challenge in recovery research is the heterogeneity of endpoint definitions across studies and centers (9,10,46). RECAST-DCM will therefore use standardized definitions and adjudication of outcomes across all treatment pathways, distinguishing remodeling, weaning, and their durability.

All participants. Death, subsequent therapies (HTx, durable LVAD, temporary MCS, structural interventions, or palliative inotropes), and HF trajectory (improvement, remission, or recovery) according to the second Universal Definition of HF (47) will be recorded. In medically treated patients, LVRR will be graded against the enrollment echocardiogram at 12 and 36 months using criteria established for DCM (48): LVRR, an LVEF increase of ≥10 points or LVEF ≥50%, plus an indexed LV end-diastolic diameter (LVEDDi) decrease of ≥10% or LVEDDi ≤33 mm/m²; partial LVRR, only one of these criteria; and normalization, LVEF ≥50% with LVEDDi ≤33 mm/m². After HTx, graft survival (freedom from death or retransplantation) and cause of death, cardiovascular (including graft-related) or non-cardiovascular, will be recorded. Transition from medical therapy to LVAD or HTx is a competing event; patients are then followed in the new pathway.

LVAD recipients. LVRR will be assessed by echocardiography, with device speed and loading conditions documented. Patients will be classified as having no LVRR; partial LVRR, that is, LVRR without a successful weaning test (low-speed or ramp testing against institution-specific criteria) (49); or myocardial recovery, a successful weaning test followed by explantation or decommissioning. Recovery is sustained if the patient remains alive without HTx or LVAD reimplantation; any of these events defines recurrence. Patients with a successful weaning test who are not weaned, for institutional, surgical, or competing-risk reasons (46,50), and those whose device is discontinued for complications will be recorded separately.All participants.

LVAD recipients.

The primary endpoint will be the highest state reached by 12 months of LVAD support (no LVRR, partial LVRR, or a successful weaning test, with or without explantation), analyzed as an ordinal outcome. Patients who undergo HTx or LVAD reimplantation or who die before 12 months will be classified by the highest state reached before that event, which will be treated as a competing risk. Most unloading-induced remodeling occurs within 12 months (8,9,11), whereas weaning may be delayed for clinical or institutional reasons; LVRR will therefore be classified as early (by 12 months) or delayed (thereafter), with 36-month analyses as sensitivity analyses. Because weaning is uncommon even in this enriched network, an ordinal endpoint and network-wide enrollment are needed to capture the more frequent state of partial LVRR. Myocardial recovery and its durability, HTx, adverse events, and survival will be analyzed as time-to-event outcomes with competing risks, over at least 36 months of follow-up.

The predictive model and endpoint thresholds have not been tested and will require external validation; this document does not constitute clinical practice recommendations. RECAST-DCM is observational, so associations cannot be interpreted causally, and patients who remain on medical therapy after evaluation for advanced HF therapies are a selected group. Availability of imaging, hemodynamic data, and biospecimens will vary between centers, which argues for prespecified definitions and transparent reporting.

## 5. Conclusion

Advanced HF is biologically heterogeneous, and the central question for decisions about HTx, durable or temporary MCS, and weaning is the likelihood of LVRR. This proposal argues for standardized, multidomain substrate assessment; RECAST-DCM, a collaboration of the VAD Wean Recovery Network and the DCM Consortium/DCM Discovery Study, will provide the prospective platform to test how these domains jointly shape LVRR and myocardial recovery and whether a model combining them can, once validated, inform the choice of advanced HF therapy.

## Data Availability

All data produced in the present study are available upon reasonable request to the authors

## Abbreviations

CAD: coronary artery disease
CMR: cardiovascular magnetic resonance
DCM: dilated cardiomyopathy
ECV: extracellular volume
EHR: electronic health record
GDMT: guideline-directed medical therapy
HTx: heart transplantation
I-CARS: INTERMACS cardiac recovery score
INTERMACS: Interagency Registry for Mechanically Assisted Circulatory Support
LGE: late gadolinium enhancement
LVEDDi: indexed left ventricular end-diastolic diameter
LVRR: left ventricular reverse remodeling
MCS: mechanical circulatory support
PPCM: peripartum cardiomyopathy
RECAST-DCM: REcovery Characterization via genetics And Substrate-phenoTyping in Dilated CardioMyopathy

## Acknowledgments

CDL thanks the CERCA Programme/Generalitat de Catalunya for institutional support. HJT is supported by the Texas Children’s Hospital Research Vision LEAPS award.

## Supplementary material

**Supplementary Figure 1.**
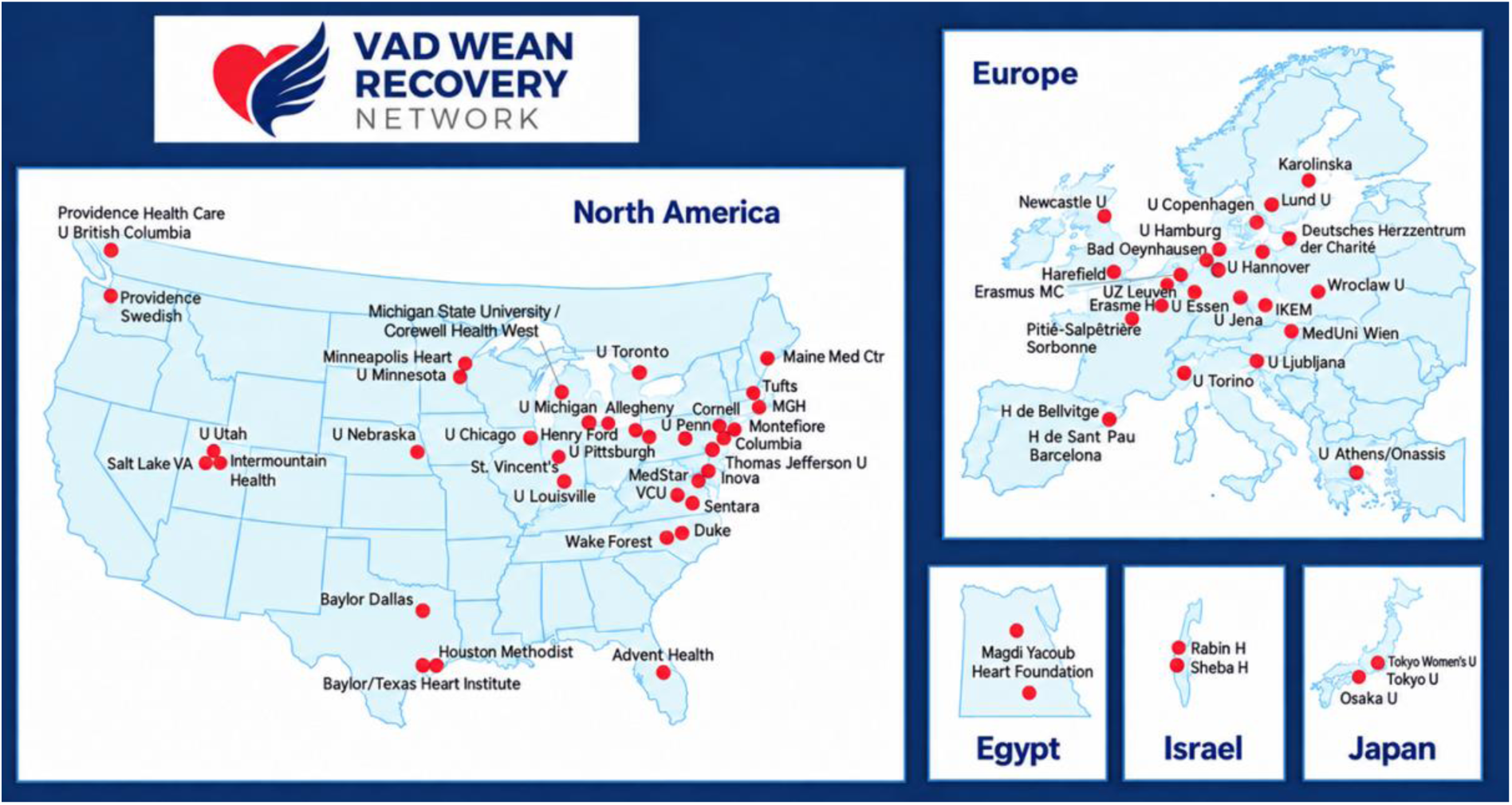
Geographic distribution of the centers participating in the VAD Wean Recovery Network. The map shows the whole Network, not only the centers that responded to the survey; one responding Working Group center is not shown.

### Survey instrument

The 80-item questionnaire was administered to one designated advanced–heart-failure specialist per participating center via Microsoft Forms. Items are reproduced below in the order presented; response options and center-level tabulations are summarized in Section 2 and Tables 1 and 2. For the October 2026 update, a short section recording the investigator, affiliation, contact details, and country of each center was added.

**Supplementary Table 1.** Structure of the survey instrument.

| **Section** | **Items** | **No.** | **Content** |
|---|---|---|---|
| A. LVAD cohort profile | 1–7 | 7 | Cohort size, age and sex, heart failure history, INTERMACS class, implantation strategy, and survival |
| B. Weaning experience | 8–13 | 6 | Weaned patients, age at weaning, INTERMACS class at implant, temporary MCS before implantation, and reasons for weaning |
| C. Ancestry, race, and ethnicity | 14–15 | 2 | Routine collection and composition of the cohort |
| D. Genetic testing | 16–20 | 5 | Routine testing, sequencing technique, patients tested, and influence on implantation and explantation decisions |
| E. Family history | 21–27 | 7 | Documentation, frequency, influence on decisions, and family history of heart failure with recovery |
| F. Triggers and barriers to genetic testing | 28–30 | 3 | Clinical factors prompting testing and reasons for not testing |
| G. Family evaluation and genetic counseling | 31–38 | 8 | Family tree, phenotype screening of first-degree relatives, counseling, and reasons for not evaluating relatives |
| H. Cardiomyopathy classification | 39–46 | 8 | Ischemic and non-ischemic diagnoses, testing in DCM with coronary artery disease, cardiomyopathies in the cohort and among weaned patients, and types weighing against implantation or weaning |
| I. Conduction disease, arrhythmia, and device history | 47–53 | 7 | Atrial arrhythmias, atrioventricular block, pacemaker, left bundle branch block, resynchronization, ventricular arrhythmias, and defibrillator |
| J. Etiology and decision-making | 54–58 | 5 | Influence of etiology on implantation and explantation, ranking by chance of recovery, and patients per etiology |
| K. Phenotype modifiers | 59–63 | 5 | Most common modifiers, frequency, influence on implantation and weaning, and ranking by chance of recovery |
| L. Advanced imaging | 64–70 | 7 | MRI, PET, and other techniques, and influence on implantation and weaning |
| M. Arrhythmias and LVAD decisions | 71–76 | 6 | Arrhythmias before implantation and during support that guide or preclude implantation or weaning |
| N. Myocardial pathology | 77–79 | 3 | Routine pathology at implantation and its use in weaning decisions |
| O. Feedback | 80 | 1 | Comments on the survey |
| **Total** | **1–80** | **80** |  |

Abbreviations as in Supplementary Table 2.

**Supplementary Table 2.** Survey items by section.

| **Item** | **Question** |
|---|---|
| **A. LVAD cohort profile (items 1–7)** |  |
| 1 | What is the total number of patients in your LVAD cohort? (alive or not alive, under support or without support at the present moment) |
| 2 | What is the mean age of your LVAD patients at the time of implantation? |
| 3 | What is the biological sex distribution of your LVAD cohort? (nº, %) |
| 4 | What is the distribution between patients with a pre-existing history of advanced heart failure and those presenting with new-onset heart failure in your cohort? (nº, %) |
| 5 | What is the distribution of INTERMACS class at implant? (1, 2, 3, 4, >4) (nº, %) |
| 6 | What are the primary strategies at the time of LVAD implantation in your cohort? Please indicate the number and percentage of patients for each category: Bridge to Transplant (BTT), Bridge to Recovery (BTR), and Destination Therapy (DT) (nº, %) |
| 7 | How many patients in your LVAD cohort are currently alive, either with or without the device? (nº) |
| **B. Weaning experience (items 8–13)** |  |
| 8 | Do you have weaned patients? |
| 9 | How many patients have been weaned? (nº) |
| 10 | What is the mean age at weaning? |
| 11 | What is the distribution of INTERMACS class at implant for weaned patients? (1, 2, 3, 4, >4) (nº, %) |
| 12 | How many of the LVAD and weaned patients needed temporary MCS before LVAD implantation? (nº, %) |
| 13 | What are the main reasons patients with LVADs are weaned off the device? |
| **C. Ancestry, race, and ethnicity (items 14–15)** |  |
| 14 | Do you routinely collect data on patients’ ancestry, race or ethnicity? |
| 15 | Could you provide the approximate racial and ethnic composition of your LVAD patient cohort? Please indicate the percentage of patients in each of the following categories: (Hispanic, African, African American, Asian, White (including European descent), Native American or Alaska Native, Native Hawaiian or Other Pacific Islander, Middle Eastern or North African, Other (please specify)) |
| **D. Genetic testing (items 16–20)** |  |
| 16 | Do you routinely perform genetic testing for patients with heart failure? |
| 17 | What type of sequencing technique do you generally use? |
| 18 | How many patients in your LVAD cohort have undergone genetic testing? (nº, %) |
| 19 | Do the results of genetic testing influence your decision-making process for LVAD implantation? |
| 20 | Do the results of genetic testing influence your decision-making process for LVAD explantation? |
| **E. Family history (items 21–27)** |  |
| 21 | Do you routinely document a family history of heart failure or cardiomyopathy in your patients? |
| 22 | How many patients had a previous family history of cardiomyopathy, HF, HTx, or sudden cardiac death? (nº, %) |
| 23 | Does a previous family history influence your decision-making process for LVAD implantation? |
| 24 | Does a previous family history influence your decision-making process for LVAD explantation? |
| 25 | Does any of your LVAD patients have a previous family history of HF with recovery? |
| 26 | Does a previous family history of HF with recovery influence your decision-making process for LVAD implantation? |
| 27 | Does a previous family history of HF with recovery influence your decision-making process for LVAD explantation? |
| **F. Triggers and barriers to genetic testing (items 28–30)** |  |
| 28 | What clinical factors would induce you to perform genetic testing? |
| 29 | Please specify any factors not listed above that would prompt you to perform genetic testing |
| 30 | What are the primary reasons for not conducting genetic studies in your LVAD patient cohort? Please specify the contributing factors |
| **G. Family evaluation and genetic counseling (items 31–38)** |  |
| 31 | Do you regularly perform a first-degree family tree? |
| 32 | How many patients do have a family tree? (nº, %) |
| 33 | Do you always perform phenotype screening of first-degree family members? |
| 34 | How many of your index cases have undergone first-degree phenotype family screening? (nº, %) |
| 35 | On average, how many family members are evaluated through comprehensive screening per LVAD patient (index case)? |
| 36 | Do you regularly perform genetic counseling? |
| 37 | Approximately how many patients with a suspected or potential genetic cause of heart failure (index cases) have undergone genetic counseling? (nº, %) |
| 38 | What are the primary reasons for not conducting family member evaluations in your LVAD patient cohort? Please specify the contributing factors |
| **H. Cardiomyopathy classification (items 39–46)** |  |
| 39 | How many patients had a previous diagnosis of ischemic cardiomyopathy? (nº, %) |
| 40 | How many patients had a previous diagnosis of non-ischemic cardiomyopathy? (nº, %) |
| 41 | Do you perform genetic testing in patients with DCM who also have significant coronary artery disease? |
| 42 | Which of the following cardiomyopathies are present in your LVAD cohort? |
| 43 | Please list any other syndromic causes of DCM not previously mentioned |
| 44 | Considering the above, what is the approximate distribution of specific types of cardiomyopathies among patients in your weaned LVAD cohort? (nº, %) |
| 45 | Are there specific types of cardiomyopathies that would lead you to decide against implanting an LVAD? If so, which ones and why? |
| 46 | Are there specific types of cardiomyopathies that would lead you to decide against weaning LVAD? If so, which ones and why? |
| **I. Conduction disease, arrhythmia, and device history (items 47–53)** |  |
| 47 | How many patients had a previous history of AFib or AFL? (n, %) |
| 48 | How many patients had a previous history of Mobitz 2 or cAVB? (n, %) |
| 49 | How many patients had a previous pacemaker implant? (n, %) |
| 50 | How many patients had a previous history of LBBB? (n, %) |
| 51 | How many patients had a previous CRT implant? (n, %) |
| 52 | How many patients had a previous history of VT, VFib or SCD? (n, %) |
| 53 | How many patients had a previous AICD implant? (n, %) |
| **J. Etiology and decision-making (items 54–58)** |  |
| **Item** | **Question** |
| 54 | Do specific HF etiologies guide you in decision-making before LVAD implant? |
| 55 | Do specific HF etiologies guide you in decision-making before LVAD explant? |
| 56 | To the best of your knowledge, please order the etiologies regarding the chance for recovery |
| 57 | Please mention an etiology not listed above that you think is relevant for myocardial recovery |
| 58 | Can you tell us the number of patients with specific etiology in your cohort? (n, %) |
| **K. Phenotype modifiers (items 59–63)** |  |
| 59 | Phenotype modifiers may impact the clinical presentation and management of DCM. Please order the most common identifiable clinical modifiers for HF in your LVAD patients |
| 60 | Considering these modifiers of HF phenotype, how many patients in your LVAD cohort had one or more of these modifiers at the time of presentation (n, %) |
| 61 | Does recognizing phenotype modifiers affect your choices prior to LVAD implantation? |
| 62 | Does recognizing phenotype modifiers affect your choices prior to LVAD weaning? |
| 63 | To the best of your knowledge, please order the relevance of phenotype modifiers regarding the chance for recovery |
| **L. Advanced imaging (items 64–70)** |  |
| 64 | When clinically feasible and based on your professional judgment, do you routinely perform MRI evaluations before LVAD implantation, regardless of insurance coverage considerations? |
| 65 | How many patients had a previous MRI? (n, %) |
| 66 | When clinically feasible and based on your professional judgment, do you routinely perform PET evaluations before LVAD implantation, regardless of insurance coverage considerations? |
| 67 | How many patients had a previous PET Scan? (n, %) |
| 68 | What other advanced imaging techniques do you use? |
| 69 | Does advanced imaging influence your decision-making process regarding LVAD implantation? |
| 70 | Does advanced imaging influence your decision-making process regarding LVAD weaning? |
| **M. Arrhythmias and LVAD decisions (items 71–76)** |  |
| 71 | Does the presence of previous arrhythmias guide you on LVAD implant? |
| 72 | Which type of arrhythmia would preclude VAD implant from your point of view? |
| 73 | Do pre-implant arrhythmias guide you on LVAD weaning? |
| 74 | Which type of pre-implant arrhythmia would preclude weaning from your point of view? |
| 75 | Do arrhythmias during MCS guide you on LVAD weaning? |
| 76 | Which type of arrhythmia during MCS would preclude weaning from your point of view? |
| **N. Myocardial pathology (items 77–79)** |  |
| 77 | Do you routinely perform a comprehensive pathological evaluation of myocardial samples obtained at the time of LVAD implantation? |
| 78 | How many had a comprehensive pathology evaluation? (n, %) |
| 79 | Did the pathology sample ever guide you on decision making for LVAD weaning? |
| **O. Feedback (item 80)** |  |
| 80 | Please share any feedback or considerations regarding this survey, as well as suggestions for future questionnaires |

Section headings were added to organize the items and were not part of the questionnaire; item wording is reproduced as administered. AFib, atrial fibrillation; AFL, atrial flutter; AICD, automatic implantable cardioverter-defibrillator; cAVB, complete atrioventricular block; CRT, cardiac resynchronization therapy; DCM, dilated cardiomyopathy; HF, heart failure; HTx, heart transplantation; INTERMACS, Interagency Registry for Mechanically Assisted Circulatory Support; LBBB, left bundle branch block; LVAD, left ventricular assist device; MCS, mechanical circulatory support; MRI, magnetic resonance imaging; PET, positron emission tomography; SCD, sudden cardiac death; VFib, ventricular fibrillation; VT, ventricular tachycardia.

